# Enhanced screening versus standard of care for preventing glaucoma in a genetic-risk-profiled group of older adults with family history: study protocol for a randomized controlled trial

**DOI:** 10.64898/2026.11.29.26369246

**Authors:** Ngoc-Quynh Le, Regina Yu, Alison Presneill, Wendy Yang, Guiyan Ni, Owen M Siggs, David A Mackey, Alex W Hewitt, Puya Gharahkhani, Stuart MacGregor

## Abstract

**Background:** Glaucoma is the leading cause of irreversible blindness globally, but often remains undiagnosed until vision loss occurs. While family history increases the disease risk by up to ninefold, polygenic risk scores (PRS) can further stratify risk in this group and may assist in optimizing screening intervals.

**Methods:** This trial aims to investigate whether more frequent screening in high-risk individuals leads to better outcomes, including differences in glaucoma incidence, reduced visual field deterioration, and decreased optic nerve damage. Patients aged between 50 and 70 years are eligible for participation if they have a first-degree relative with glaucoma but no prior glaucoma diagnosis or treatment. The study will focus on persons in either high or low predicted risk groups, based on a PRS-integrated risk prediction model. Participants in the top 25% risk group (N=300) are denoted high risk; those in the bottom 25% (N=150) are denoted low risk. Participants in the high predicted risk group will be randomized to either an intervention (six monthly eye examinations) or a control group (standard of care of eye examinations every two years) in a 1:1 ratio to test if the intervention affects glaucoma outcomes. Additionally, we will also compare the high-risk intervention (top 25%) group versus the low-risk (bottom 25%) group (seen six monthly) to test if the genetics-based risk prediction algorithm can predict the need for glaucoma treatment. All groups will be followed for the study duration of four years.

**Discussion:** This trial aims to investigate the PRS utility in determining an appropriate screening interval for individuals at high risk of glaucoma, providing evidence for its implementation in the Australian healthcare system in the future. Since there is no current cure for glaucoma, and half of the cases remain undetected, this approach may support timely diagnosis and prevent blindness.

**Trial registration:** Australian New Zealand Clinical Trials Registry ACTRN12625001201460. Registered on 31 October 2025.

## Structured summary {1b}

**Table 1.**
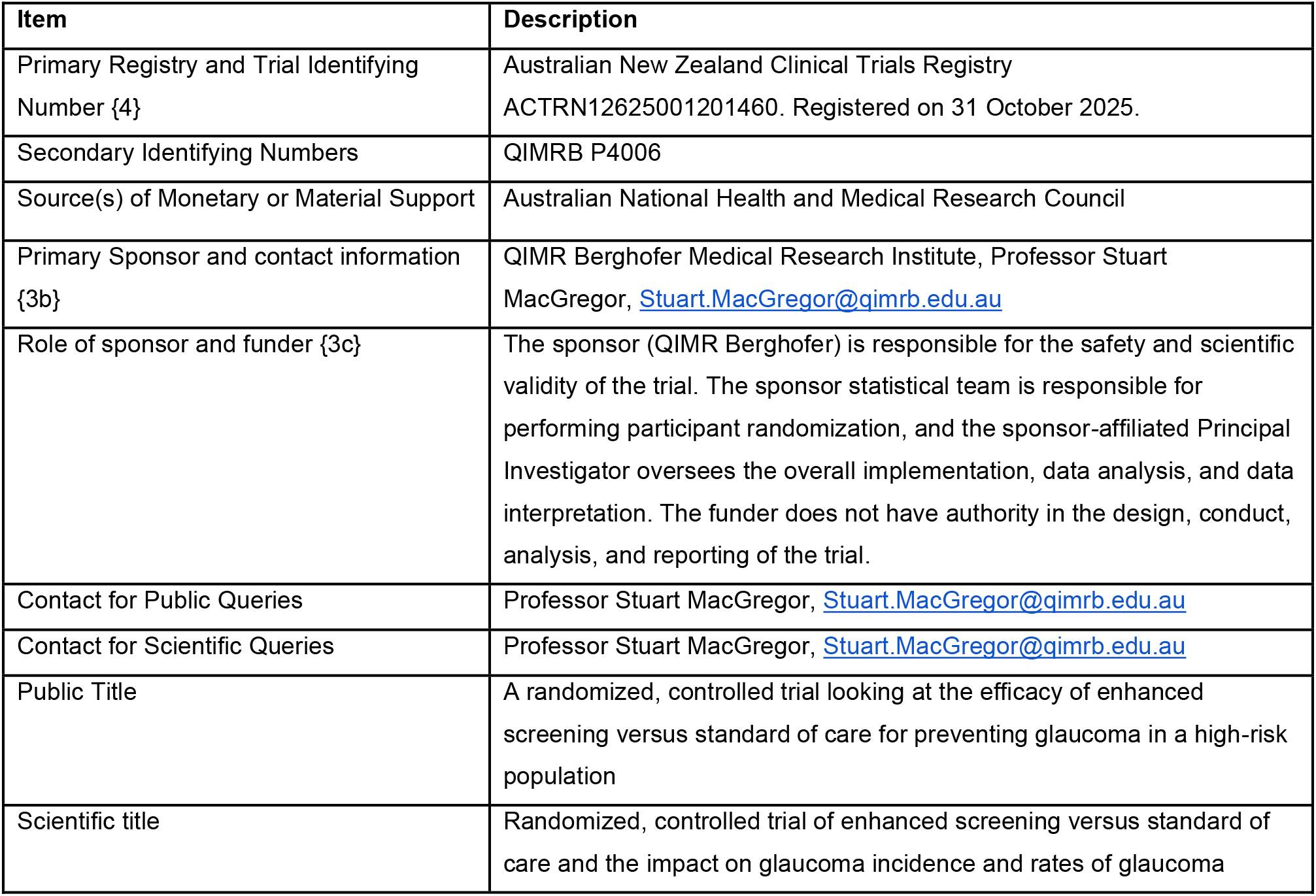
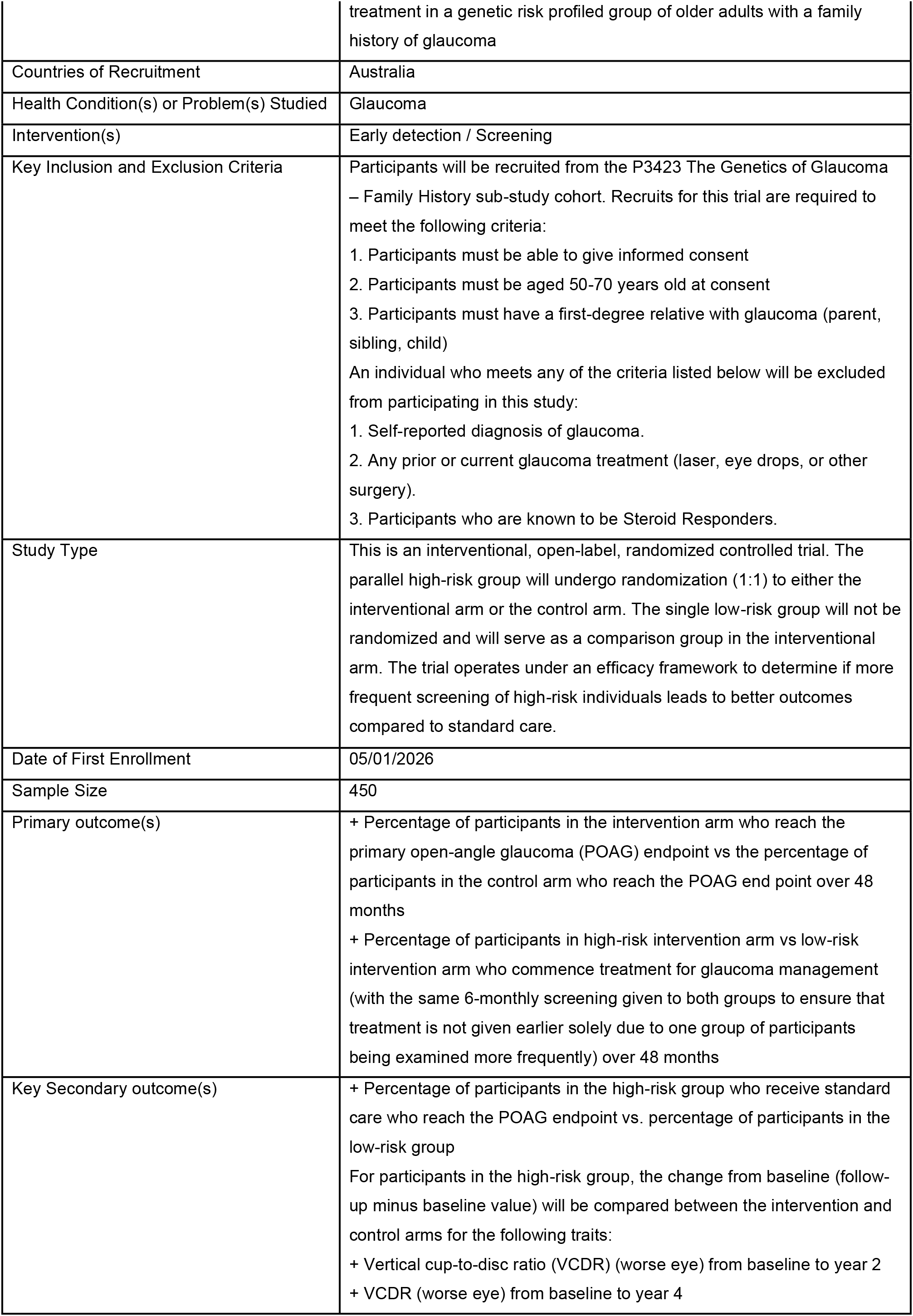
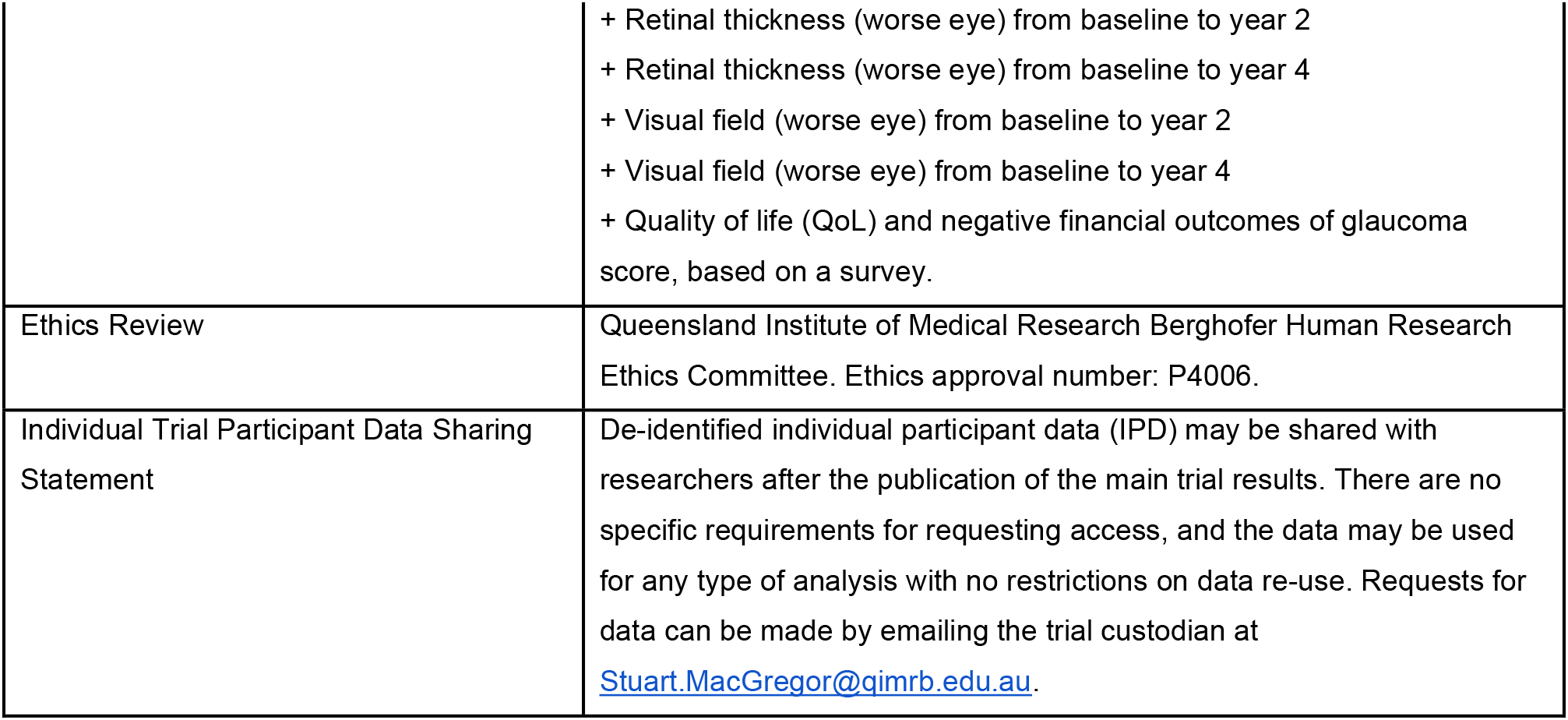
WHO Trial Registration Data Set.

## Protocol version {2}

Protocol No: P4006. Version: 1.5. Date: 10th November 2025.

## Introduction

### Background and rationale {9a}

Glaucoma is a group of ocular disorders with a multifactorial etiology, clinically characterised by the degeneration of the optic nerve and accompanying loss of visual field. Glaucoma is the leading cause of irreversible blindness worldwide. The global prevalence of glaucoma is approximately 2.0%, and 80 million people have been affected by 2020 [1]. The prevalence in Australia is approximately 3% in individuals over 50 years, and as the percentage of the population falling into older age brackets increases, both the number of affected individuals and the disease severity will increase [2]. The most common subtype of glaucoma is primary open-angle glaucoma (POAG), accounting for 75% of cases worldwide [1]. It is asymptomatic in the early stages, but the natural history involves a progressive loss of peripheral vision, at significantly varying rates among individuals, ultimately leading to total blindness in advanced cases [3]. As there is currently no cure for this disease, a strategy for identifying individuals at high risk prior to the clinical onset is vital.

Genome-wide association studies (GWAS) for glaucoma have been highly successful in identifying specific genetic underlying disease risk and in providing novel insights into disease etiology. By leveraging GWAS findings, risk prediction based on a polygenic risk score (PRS, a person-specific index of disease risk based on genetics) offers a means to identify high-risk individuals before clinical symptoms manifest. Currently, almost 50% of the POAG cases go undiagnosed until damage to the optic nerve occurs, resulting in subsequent vision loss [4,5]. Identifying these individuals early is therefore clinically beneficial, enabling intervention using ocular hypertension treatments proven to halt or delay disease progression [6].

Additionally, risk-stratified screening and proactive disease management may help lower healthcare expenses by limiting unnecessary screening among low-risk individuals and reducing the requirement for costly surgical procedures.

Our approach in this study will be to investigate the utility of our genetic risk scores to predict the future development of glaucoma and to assess if those at the highest predicted risk will benefit from more frequent screening (and hence earlier treatment) for glaucoma. Although glaucoma is relatively uncommon in the general Australian population, about 10% of Australians have a family history of the disease. Our approach is hence to focus on this 10%, with these people on average being at up to nine times increased risk of disease [7]. In recent work, we showed that while the average risk is increased in everyone with family history of glaucoma, people with high genetic risk (high PRS) are at even higher risk, with 37% of participants at very high risk (high PRS plus an affected first degree relative) in one of our cohort studies having glaucoma. We replicated this result in a further Australian cohort and have also examined this in our Genetics of Glaucoma study (GOGs) [8]. In GOGs, we followed a pilot set of 130 participants who did not report having glaucoma in 2020; at the 2024 eye examination, we found that 33% of those with family history and a high PRS had either developed glaucoma or become glaucoma suspects, strongly suggesting that the risk for this population group was extremely high. The analogous figure in the low-risk genetic group was only 11%, suggesting that the genetic tests were able to clearly separate the groups by risk. We modelled the risk of a person developing glaucoma in the Blue Mountains Eye Study, a unique study where all persons were given longitudinal eye examinations to identify all glaucoma cases in a general population cohort.

Persons in the Blue Mountains Eye Study with family history and a high PRS were predicted to have a 10% chance of developing glaucoma over the next four years, while those with family history but a low PRS were predicted to have a less than 0.5% chance of developing glaucoma over the next four years.

The trial will focus on the group of people with family history and a high PRS and assess if PRS-integrated risk stratification can assist with identifying and appropriately monitoring and treating those at the highest risk of glaucoma. When complete, the trial is anticipated to provide evidence to support the use of PRS for determining an appropriate screening interval for people at high risk of glaucoma, assisting with timely diagnoses, and preventing blindness.

In our ongoing study (GOG), a Family History sub-study was conducted to prospectively follow-up participants with a family history of glaucoma who are at different genetic risk (low-, middle-, and high-risk) to assess and compare the incidence of glaucoma, visual field loss, and optic nerve damage between these risk categories. The cohort profile of participants in the Family History sub-study includes individuals aged 50-70 years old who reported having a first-degree relative with glaucoma (parent, sibling, child) and self-reported no diagnosis of glaucoma.

For this clinical trial, participants will be recruited from the Family History sub-study cohort of individuals. Of those at high genetic risk based on a PRS-integrated multivariable risk prediction model, half will be invited to get six-monthly screens over four years, while the other half will receive standard care, which is one check-up every two years. We will then compare the incidence of glaucoma, visual field loss, and optic nerve damage between these two groups to investigate whether frequent screening based on the genetic risk scores reduces glaucoma risk (primary objective 1) and thereby providing evidence for the clinical utility to implement in the Australian healthcare system in the future. We will also consider a group at low genetic risk, to allow assessment of whether genetic risk is a predictor of need for glaucoma treatment (primary objective 2) or whether genetic risk is a predictor of development of glaucoma given standard (2-yearly) screening (secondary objective).

### Explanation for the choice of comparator {9b}

According to the RANZCO collaborative care guidelines for eye professionals, the standard glaucoma management pathway for high-risk individuals consists of eye examinations at least every two years. However, 50% of glaucoma cases in Australia currently remain undiagnosed until clinical onset or irreversible optic nerve damage has occurred. The control group will follow the current standard of care with the two-yearly screening interval for the four-year duration of the study to reflect the management guidelines for high-risk individuals. By comparing this standard to a six-monthly screening intervention, the trial aims to determine if a PRS-integrated risk stratification approach can improve early detection and reduce disease diagnoses in high-risk populations. A two-yearly screening arm is not applied for the low-risk group, as it would likely be uninformative compared to the six-monthly exams due to the low expected rate of glaucoma in that group.

### Objectives {10}

#### Primary objectives

- To assess if increasing screening frequency to every six months for individuals at high genetic risk reduces POAG risk compared to the current two-yearly standard of care over a 48-month period.
- To prospectively assess if high-risk versus low-risk groups differ in the initiation rate of glaucoma treatment when both groups receive a six-monthly screening protocol, thereby testing genetic risk as a predictor of clinical need.

#### Secondary objectives

- To prospectively assess if genetic risk is a predictor of glaucoma development by comparing incidence rates between the high-risk group who receive standard care and the low-risk cohort.
- To quantify changes in the worse eye from baseline to year 2 and year 4 regarding:

◦ Vertical cup-to-disc ratio (VCDR)
◦ Retinal thickness in microns
◦ Visual field mean deviation
- To evaluate changes in QoL and negative financial outcomes of glaucoma, using a ten-point scale derived from patient-reported outcome survey.

## Methods: Patient and public involvement, and trial design

### Patient and public involvement {11}

Participants directly contribute data on their QoL and negative financial outcomes associated with glaucoma via a patient-reported outcome survey designed for the trial. During the trial conduct, annual newsletter updates will be employed to maintain regular contact with participants. Participants may skip stressful or upsetting questions in the online survey. If stressed or anxious, the participant can speak to a research team member to discuss and have the opportunity to withdraw with no reason at any time. In the reporting phase following the trial’s completion, participants will have the opportunity to know which arm of the study they were in. Participants who opt to receive this information will be given an information sheet, and as a goodwill gesture, will also be offered a 30-minute telemedicine appointment with a genetic counsellor to answer any questions they may have about the results.

### Trial design {12}

This is an open-label, randomized controlled trial designed under an efficacy framework. The trial utilizes a PRS-integrated risk stratification design to evaluate two primary cohorts: a high-risk group (top 25% of predicted risk) and a low-risk group (bottom 25% of predicted risk).

Participants will be recruited from the P3423 The Genetics of Glaucoma – Family History sub-study cohort based on their risk of glaucoma. They will complete a baseline eye examination with the optometrist and then be followed up for four years. Participants have given saliva samples with the deoxyribonucleic acid (DNA) extracted at QIMR Berghofer and then genotyped on an Illumina GSA microarray. Their genetic data was then used to compute a PRS that predicts a person’s glaucoma risk and how it compares to others in the population. The PRS weights for each genetic marker are the same as those derived by Seonix Bio in their NATA-accredited glaucoma genetic risk stratification score. Given that some aspects of the data collection/genotyping for the trial are collected in a research setting and not NATA-accredited, the PRS used in the trial is for research use only.

Participants in the high predicted risk group (N=300) will be randomized to one of two study arms with a 1:1 ratio: the intervention arm, which will receive eye examinations at baseline and every six months, and the control arm, which will receive standard of care, including eye examinations at baseline and every two years (as recommended by RANZCO and Glaucoma Australia), for the study duration of four years.

Participants in the low predicted risk group (N=150) will be assigned to the six-monthly intervention arm without randomization. The study arm (intervention vs. control) will not be blinded; however, the glaucoma risk group (high vs. low predicted risk) will be blinded to both the participants and the assessing optometrists/ophthalmologists.

## Methods: Participants, interventions and outcomes

### Trial setting {13}

Participants will be recruited from the P3423 The Genetics of Glaucoma – Family History sub-study cohort in Australia. Randomization will be performed by the Statistical team at QIMR Berghofer according to the statistical plan.

### Characteristics of the people who are needed for the trial

**Table 2.** PRO EDI Characteristics.

| **Characteristic** | **The people we would expect to see included** |
|---|---|
| Age | 50-70 years at consent |
| Sex | Both males and females are eligible for the trial. Sex will be used as a covariate in statistical analysis. |
| Gender | The trial expects to include both men and women. |
| Race, ethnicity and ancestry | The trial will include a diverse range of participants recruited from the P3423 Genetics of Glaucoma – Family History sub-study, which currently comprises individuals of European (EUR), Middle Eastern, East Asian (EAS), South Asian (SAS), and Hispanic/American (AMR) ancestries, identified via a genetics similarity clustering approach. Self-reported ethnicity will also be collected in the study’s baseline patient-reported outcome surveys. |
| Socioeconomic status | The trial will include a diverse range of socioeconomic backgrounds. Personal demographic information, medical costs (treatment – medications, laser, surgical, and any follow-up visits), loss of productivity (job, driving), and caregiver costs will be collected via self-report at baseline and through interim outcome surveys. These data will be used to evaluate negative financial outcomes associated with glaucoma as a secondary objective. |
| Geographic location | Participants will be recruited from all Australian states and territories, including New South Wales, Queensland, South Australia, Tasmania, Western Australia, Victoria, the Australian Capital Territory, and the Northern Territory. The trial will be centrally coordinated at QIMR Berghofer in Brisbane, Queensland. Clinical care requirements will be provided by the existing list of participating optometrists across Australia who have agreed or participated in collecting clinical data for P3423 Genetics of Glaucoma – Family History Sub-study cohort, from which the trial participants will be recruited. |
| Other characteristics relevant to the trial | Participants must have a first-degree relative with glaucoma, no prior glaucoma diagnosis; those known to be Steroid Responders are not eligible. Those eligible will be stratified into high or low predicted risk groups. |

### Eligibility criteria for participants {14a}

To be eligible for participation in this study, an individual must fulfil all of the following criteria:

- Participants must be able to give informed consent.
- Participants must be aged 50-70 years old at consent.
- Participants must have a first-degree relative with self-reported glaucoma (parent, sibling, child).

An individual who meets any of the following criteria will be excluded from participating in this study:

- Self-reported diagnosis of glaucoma.
- Any prior or current glaucoma treatment (laser, eye drops, or other surgery).
- Participants known to be Steroid Responders.

### Eligibility criteria for sites and those delivering interventions {14b}

Examining optometrists are from an already existing list of participating optometrists across Australia who have agreed to or participated in collecting clinical data for P3423 Genetics of Glaucoma – Family History Sub-study cohort, from which the trial participants will be recruited. The study team will monitor compliance in completing the eye examination data collection and interim surveys, staying in touch with both participants and health professionals for maintaining source data. A qualified ophthalmologist will review participant records and make the final assessment of glaucoma status for all participants at baseline, as well as review a percentage of assessments made by optometrists at designated time points as part of the quality assurance process. A separate qualified ophthalmologist will serve as the medical monitor for any reported adverse events (AEs) or serious adverse events (SAEs).

### Who will take informed consent? {32a}

Trained Clinical Research Assistants from the Statistical Genetics Lab, QIMR Berghofer, will obtain informed consent. Prior to recruitment and enrollment in the study, each potential participant will receive a full explanation of the study’s nature and objectives, and a copy of the Participant Information Sheet and Consent Form for their review. The clinical research assistants will make a follow-up call within two months of initial contact to address any questions related to the study. Consent will be obtained through a signed informed consent form via paper copy or wet-ink signature on the REDCap form.

### Additional consent provisions for collection and use of participant data and biological specimens {32b}

No ancillary study is planned for this trial that requires further consent provisions for collecting or using participant data or biological specimens beyond the trial objectives.

## Intervention and comparator

### Intervention and comparator description {15a}

The intervention arm of the trial includes a random half of the high-risk group (top 25% of predicted risk) and the entire low-risk group (bottom 25% of predicted risk). The intervention arm will follow an enhanced screening protocol involving eye examinations at baseline and every six months over the study duration of four years.

The control arm includes the remaining half of the high-risk group. This arm will follow the standard care involving eye examinations at baseline and every two years, as recommended by RANZCO and Glaucoma Australia, over the study duration of four years.

Both arms will complete a baseline survey and interim surveys at the 24-month and 48-month time points.

Examinations will be administered by qualified optometrists across Australia who have agreed to or participated in collecting clinical data for P3423 Genetics of Glaucoma – Family History Sub-study cohort. Records of all participants at baseline visit and a percentage of optometrist-given assessments at designated time points will be reviewed by a qualified ophthalmologist to make a final decision on glaucoma status.

Participants are stratified into risk groups using a genetics-based multivariable risk prediction model that incorporates the following predictive factors: age, sex, PRS, *MYOC* Gln368Ter carrier status, and specific first-degree family history categories (one affected parent, one affected sibling, or at least two affected first-degree relatives). We calculate the absolute risk on the logit scale for each participant according to the following formula:

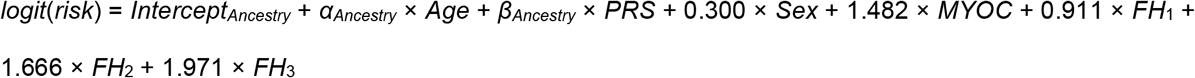

Weights for these variables were estimated based on evidence from cohort and case-control studies. The weight for sex, which is 0.300 for males (coded 1 for males, 0 for females), reflects the relatively modest but consistent estimate from previous sufficiently powered studies [5,9,10].

Family history weights were estimated using the QSkin Sun and Health Study participants aged 50-70 years with self-reported glaucoma and first-degree family history status, and categorised (yes=1, no=0) as one affected parent (FH_1_ = 0.911), one affected sibling (FH_2_ = 1.666), or at least two affected first-degree relatives (FH_3_ = 1.971). We estimated that there was some correlation between family history status and the PRS, although the mediating effect was small, and hence we assumed in the risk modelling below that the PRS and family history status were independent (Le et al, in preparation).

The MYOC variable represents the number of *MYOC* Gln368Ter risk alleles (0, 1, or 2). Carrier status for the *MYOC* Gln368Ter risk allele is determined using both direct genotyping and TOPMed imputation. Participants are identified as carriers only if both the direct genotype and the imputed best-guess genotype determined based on genotype probability indicate the presence of the risk allele [11]. The effect size of carrying the *MYOC* Gln368Ter risk allele (1.482) was derived from the UK Biobank (UKB) data [12], considering that *MYOC* Gln368Ter status and PRS exhibit independent and additive effects on glaucoma risk [11].

The multi-ancestry PRS are adjusted for the first five ancestry principal components (PCs). To do this, we compute PCs using the 1000 Genomes (1000G) Phase 3 reference panel (including 2,500 individuals across EUR, AFR, EAS, SAS, and AMR populations) and project each target individual into this genetic ancestry space. We then apply both mean and variance normalization, yielding a PRS for each individual that is standardized to have mean of 0 and a variance of 1 within their respective genetic ancestry group.

We identify genetic ancestries of participants through genetic similarity clustering, using UKB and 1000G as reference datasets. Participants are assigned one of five groups: European, Middle Eastern, East Asian, South Asian, and Hispanic/American to apply the ancestry-calibrated estimates for the Intercept, Age effect (α), and PRS effect (β), as summarized in Table 3. Since all study participants have one or more close relatives with glaucoma, the mean PRS is expected to be higher than the general population (where the PC adjusted mean PRS is 0), with our recent work showing the PC adjusted mean was approximately 0.5 (Le et al., in preparation).

**Table 3.** Intercepts, age effects, and PRS effects calibrated by ancestry.

| **Ancestry** | **Intercept** | **Age effect (α)** | **PRS effect (β)** | **Calibration source** |
|---|---|---|---|---|
| European | -12.550 | 0.116 | 1.218 | Blue Mountains Eye Study [10] |
| East Asian | -10.372 | 0.092 | 0.487 | UK Biobank [10] |
| South Asian | -9.558 | 0.084 | 0.690 | UK Biobank [10] |
| Middle Eastern | -8.919 | 0.083 | 0.957 | Case-control study (Le et al., in preparation) |
| Hispanic/American | -8.619 | 0.084 | 0.714 | Case-control study (Le et al., in preparation) |

Based on the above parameters, we computed the estimated absolute risk in the first 592 individuals from the Genetics of Glaucoma – Family History Sub-study who had completed an optometry visit and who had complete data on each of the above variables. The upper 25th percentile for absolute risk was 0.059735 (rounded down from 0.059736) and the lower 25th percentile for absolute risk was 0.010044 (rounded up from 0.010043), with these used as thresholds for study inclusion as high and low risk groups, respectively. These group thresholds will be maintained as study recruitment continues until there are 300 persons in the high-risk group and 150 persons in the low-risk group.

The above risk prediction model meant that the allocated risk group depended primarily on PRS, although predicted risk was also adjusted for other key variables such as age and number of affected close relatives. Most high risk group individuals were in their 60s, although some persons in their 50s were selected if they had a very high PRS; e.g. holding other variables constant, a European ancestry person aged 58 with a standardized PRS score of 2 (∼98th PRS percentile) would have the same predicted risk as a person aged 68.5 with a standardized PRS score of 1 (∼84th PRS percentile); this is because the effect on risk due to PRS (+1 × 1.218) exactly cancels out the effect of age (-10.5 × 0.116).

### Criteria for discontinuing or modifying allocated intervention/comparator {15b}

Participation in the allocated intervention/comparator will be discontinued due to a participant’s request, a decision by the investigator or sponsor, or the premature termination or suspension of the study. Participants can withdraw from the trial at any time and for any reason, without affecting their future medical care from the physician or within the institution.

The investigator and/or sponsor can decide to withdraw a participant from the trial at any time prior to study completion due to participant non-compliance, death, or loss to follow-up (defined as not returning for scheduled visits on multiple occasions, with gaps of more than 12 months in between visits).

Furthermore, the sponsor, principal investigator, ethics committee, and regulatory authorities may suspend or terminate the study prematurely if they determine there are unexpected, significant, or unacceptable risks to participants, inadequate compliance with protocol requirements, incomplete and/or non-evaluable data, or there is a determination of futility.

### Strategies to improve adherence to intervention/comparator {15c}

The study team will maintain contact with both participants and health professionals to monitor compliance with the eye examination schedule. If a participant misses a scheduled clinic visit, the trial staff will try to contact the participant via telephone or post to reschedule the visit as soon as possible. Compliance is further encouraged by offering a $100 e-gift voucher at the 24-month and 48-month time points exclusively to participants who have completed all requested trial eye examinations.

### Concomitant care permitted or prohibited during the trial {15d}

No medications or treatments are mandated by the study, and no simultaneous care is prohibited during the trial. However, if any evidence indicative of glaucoma is detected, participants will be referred to develop a collaborative care plan and may receive all necessary treatments under usual standards of care. Patients who commence treatment for glaucoma will continue to be monitored according to protocol for their allocated study arm.

### Ancillary and post-trial care {34}

The study sponsor complies with the Medicines Australia “Guidelines for Compensation for Injury Resulting from Participation in a Company-Sponsored Clinical Trial” and maintains a No-Fault Compensation for Clinical Trials insurance policy. Additionally, the study sponsor agrees to indemnify the investigators against any claims for damages arising from unforeseen injuries, including death, that may be a direct result of the participant’s involvement in the study, provided that the claim is not due to the fault or negligence of the participants, investigators, hospital, institution, or ethics committee.

The participants who withdraw from the trial will be referred to clinical care. At the end of the trial, participants are given the option to be informed of their allocated study arm and their predicted risk. Those who opt to receive this information will be provided with an information sheet and be offered a 30-minute telemedicine appointment with a genetic counsellor to answer questions related to their results.

### Outcomes {16}

The POAG endpoints of interest are “Likely or Definite POAG” and “POAG suspect”. These will be defined by a panel of three fellowship trained ophthalmologists masked to the participant’s PRS profile, who will grade clinical data and independently assign a diagnosis “No signs of POAG”, “POAG suspect”, or “Likely or Definite POAG” for each participant. Consensus on each participant’s clinical classification will be reached by discussion prior to analysis. “Likely or Definite POAG” is defined as occurrence of at least two of:

1. Visual field abnormality consistent with POAG and/or
2. RNFL or Ganglion Cell Complex thinning consistent with POAG and/or
3. Nerve head excavation consistent with POAG

“Suspected POAG” is defined as at least one of:

1. RNFL or Ganglion Cell Complex thinning suggestive of POAG or
2. Nerve head excavation suggestive of POAG.

#### Primary outcomes

- Percentage of participants in the intervention arm who reach the “Likely or Definite POAG” endpoint vs. percentage of participants in the control arm who reach the “Likely or Definite POAG” endpoint.
- Percentage of participants in the high-risk intervention arm vs the low-risk intervention arm who commence treatment for glaucoma management.

#### Secondary outcomes

- Percentage of participants in the high predicted risk group who receive standard care who reach the POAG endpoint vs. percentage of participants in the low predicted risk group
- Percentage of participants in the intervention arm who reach the “POAG suspect” endpoint vs. percentage of participants in the control arm who reach the “POAG suspect” endpoint.

For participants in the high-risk group, the change from baseline (follow-up minus baseline value) will be compared between the intervention and control arms for the following traits:

- VCDR (worse eye) from baseline to year 2. Subgroup analysis will also be performed based on the stratified risk group.
- VCDR (worse eye) from baseline to year 4. Subgroup analysis will also be performed based on the stratified risk group.
- Retinal thickness in microns (Global average peripapillary retinal nerve fibre layer thickness, worse eye) from baseline to year 2. Subgroup analysis will also be performed based on the stratified risk group.
- Retinal thickness in microns (Global average peripapillary retinal nerve fibre layer thickness, worse eye) from baseline to year 4. Subgroup analysis will also be performed based on the stratified risk group.
- Visual field (mean deviation in the worse eye) from baseline to year 2. Subgroup analysis will also be performed based on the stratified risk group.
- Visual field (mean deviation in the worse eye) from baseline to year 4. Subgroup analysis will also be performed based on the stratified risk group.
- Quality of life (QoL) and negative financial outcomes of glaucoma score, based on a survey (10-point scale based on patient-reported outcome survey). Subgroup analysis will also be performed based on the stratified risk group.

For each of the above endpoints an exploratory subgroup analysis will be run, examining if the results differ by sex or age group.

### Harms {17}

This study poses no direct harm to participants. Being invited into the study may be a sensitive issue, which could cause some discomfort. Some questions in the online survey could be stressful or upsetting; and additional eye examinations may cause anxiety. These are addressed by allowing participants to skip any questions or withdraw at any time.

Potential harms include the detection of new, glaucoma-related ocular findings, such as ocular hypertension, optic nerve shape changes, and thick/thin cornea. Other potential harms include the detection of new, non-trial-related medical conditions, such as keratoconus, age-related macular degeneration, cataract, diabetic retinopathy, farsightedness, nearsightedness, astigmatism, eye infection, eye injuries, or exacerbation of pre-existing conditions identified during a scheduled eye examination. Conditions specifically related to the ocular/ophthalmic area will be reported as adverse events, categorized by severity, and their causal relationship with the study interventions will be assessed by the clinical investigator.

### Participant timeline {18}

**Table 4.** Trial participant timeline.

| Trial period | Enrollment | Allocation | Post-allocation |  |  |  |  |  |  | Close-out |
| Timepoint (months) | -2 to 0 | 0 | 6 | 12 | 18 | 24 | 30 | 36 | 42 | 48 |
|---|---|---|---|---|---|---|---|---|---|---|
| **ENROLLMENT** |  |  |  |  |  |  |  |  |  |  |
| Eligibility screening | X |  |  |  |  |  |  |  |  |  |
| Informed consent | X |  |  |  |  |  |  |  |  |  |
| Randomization (High-risk only) |  | X |  |  |  |  |  |  |  |  |
| **INTERVENTIONS** |  |  |  |  |  |  |  |  |  |  |
| **Intervention arm:** |  |  |  |  |  |  |  |  |  |  |
| Eye examination |  |  | X | X | X | X | X | X | X | X |
| **Control arm:** |  |  |  |  |  |  |  |  |  |  |
| Eye examination |  |  |  |  |  | X |  |  |  | X |
| **ASSESSMENTS** |  |  |  |  |  |  |  |  |  |  |
| Baseline survey | X |  |  |  |  |  |  |  |  |  |
| Baseline eye examination | X |  |  |  |  |  |  |  |  |  |
| Interim surveys |  |  |  |  |  | X |  |  |  | X |
| **Clinical outcomes:** |  |  |  |  |  |  |  |  |  |  |
| Intraocular pressure (IOP), visual field index (VFI), VCDR, and retinal thickness | X |  | X* | X* | X* | X | X* | X* | X* | X |
| Glaucoma status review | X |  | X* | X* | X* | X | X* | X* | X* | X |

\* Assessments at these timepoints are only for the intervention arm

### Sample size {19}

#### Primary Objective 1

This objective (Primary Objective 1) is the primary consideration for power and for potential early stopping of the trial. Based on pilot data and on statistical modelling from our Genetics of Glaucoma study, we anticipate that at least 10% of high-risk participants will develop glaucoma in the next 4 years (primary outcome). With 150 people in both the intervention and control arms, and assuming that glaucoma risk is reduced (i.e., a one-sided statistical test) fourfold in the intervention arm, we will have 81% power to distinguish between the groups at a significance level of 2.46%. This level is based on a 2.5% significance threshold, but with an adjustment for the planned interim analysis.

We also considered varying some of the assumptions made to estimate power. We considered whether the reduction in glaucoma risk in the intervention arm was reduced to threefold, and power remained acceptable (67%). Similarly, if the sample size is smaller due to attrition (loss to follow-up) or other effects on the overall study size, our power will be reduced; with a 20% reduction in sample size, our power will be 71%.

#### Primary Objective 2

This objective is secondary to Primary Objective 1, and due to the nature of the objective, it is likely to have greater statistical power. Rather than focusing on glaucoma diagnosis, Primary Objective 2 focuses on whether the risk classification based on the genetic test makes a person more likely to require treatment.

Primary Objective 2 compares the proportion of participants who require treatment in the high-risk intervention group (six-monthly screening) with the proportion who require treatment in the low-risk intervention group (six-monthly screening). Given that we anticipate at least 10% of high-risk participants will develop glaucoma, more than this number will commence treatment. In contrast, our modelling based on pilot data predicts that the low-risk group will have less than 0.5% probability of developing glaucoma in the next four years. Even if a larger number, up to 1%, begin treatment (e.g., due to early signs of glaucoma), the comparison is between a greater than 10% proportion receiving treatment in the high-risk group and approximately 1% receiving treatment in the low-risk group. The power for this scenario is hence better than the power in Primary Objective 1. With a one-sided test and a significance level of 2.5%, the power is 97% with N=150 in each arm and comparing an approximate 10% proportion versus an approximate 1% proportion.

Primary Objectives 1 and 2 address two different hypotheses: (1) the effect of the screening duration intervention on the development of glaucoma and (2) the effect of the genetic test in determining how frequently glaucoma treatment is commenced. Hence, we do not propose correcting for multiple comparisons, as such comparisons are typically only warranted when the same hypothesis is considered multiple times.

### Recruitment {20}

Participants will be recruited from the P3423 Genetics of Glaucoma – Family History sub-study cohort, an existing, highly targeted pool that allows us to efficiently identify 300 high-risk and 150 low-risk participants. The trial utilizes the network of participating optometrists across Australia who have already collaborated in the P3423 cohort, facilitating national participation. Eligible candidates will be contacted by the research team via telephone, email, and postal mail.

In addition to that, financial strategies will be employed to encourage enrollment. Participants who enrol but are withdrawn by staff at baseline due to not meeting eligibility criteria will be offered a $100 e-gift voucher for their time. We will reimburse out-of-pocket expenses for all participants, including those selected for the more frequent eye checks who may not be eligible for a Medicare-rebated eye check. Any additional optometry visits relating to the clinical data collected for the trial will also be paid for by the trial.

## Assignment of interventions: randomization

### Sequence generation: who will generate the sequence {21a}

Sequence generation will be managed by the Statistical Team at QIMR Berghofer using the blockrand R package. This team will operate independently of the clinical research staff who work directly with participants to ensure the integrity of the allocation process.

### Sequence generation: type of randomization {21b}

The trial utilizes restricted block randomization with randomly permuted block sizes to assign participants to their respective study arms. Randomization will be applied only to the high-risk group, where 300 participants will be randomized in a 1:1 allocation ratio to either the intervention arm or the control arm. Participants in the low-risk group will not be randomized, and all will be enrolled into the intervention arm.

### Allocation concealment mechanism {22}

Allocation will be concealed via the REDCap Randomization module. The allocation sequence generated by the independent statistician will be uploaded to the secure REDCap platform. The allocation sequence will then be housed centrally within REDCap and be concealed from investigators and research assistants until the assignment is made.

### Implementation {23}

The research assistants will be responsible for screening and enrolling participants and will not have access to the random allocation sequence or specific blocking details generated by the statistical team. Once eligibility is confirmed, consent from participants is obtained, and their data enters the secure REDCap platform, the system will automatically perform the assignment. This ensures the assignment is unpredictable and prevents selection bias.

## Assignment of interventions: blinding

### Who will be blinded {24a}

Glaucoma risk groups (high predicted risk vs. low predicted risk) will be blinded to trial participants, optometrists who perform eye examinations, and ophthalmologists who assess glaucoma status. The assigned intervention (eye exam frequency) will not be blinded.

### How will blinding be achieved {24b}

Blinding for glaucoma predicted risk will be achieved by managing data centrally. The participants’ DNA has been extracted at QIMR Berghofer, and the resulting predicted risk is held exclusively by the research team.

### Procedure for unblinding if needed {24c}

Unblinding of the glaucoma predicted risk will not occur until the trial is completed. At the end of the 48-month study duration, or after the 24-month interim if the study is terminated early due to a statistically significant difference between the intervention and control arms for Primary Objective 1, participants will have the option to be informed of their predicted risk. Those who choose to receive this information will be given an information sheet and offered a 30-minute telemedicine appointment with a genetic counsellor to discuss their results.

## Data collection and management

### Plans for assessment and collection of outcomes {25a}

Clinical parameters, including IOP, VFI, VCDR, and retinal thickness, will be collected via eye examinations conducted by qualified optometrists. For all participants at the baseline visit, a qualified study ophthalmologist will further review their records and make final assessments of glaucoma status (either glaucoma or glaucoma suspect).

As part of the quality assurance process:

- At 24-month and 48-month time points, the qualified ophthalmologist will review glaucoma status assessments given by optometrists for all participants who meet one or more of the initial clinical thresholds (IOP ≥21mmHg, VFI ≤98%, VCDR >0.6) and for 10% of participants who do not meet any of the clinical thresholds.
- At 6, 12, 18, 30, 36, and 42-month time points, the qualified ophthalmologist will also review records for 25% of those meeting one or more of the initial clinical thresholds and 2% of those who do not meet any of the clinical thresholds to confirm their glaucoma status. At each of these interim time points, if quality assurance indicates less than 90% similarity between optometrists’ assessments and the ophthalmologist’s review, the study ophthalmologist will review records for all participants meeting one or more of the initial clinical thresholds and for a total of 10% of those who do not meet any of the clinical thresholds.

In the event of disagreement, the ophthalmologist’s opinion will be used as the final determination of glaucoma status.

### Plans to promote participant retention and complete follow-up {25b}

Retention is promoted by offering a $100 e-gift voucher at the 24-month and 48-month time points exclusively to participants who have completed all requested trial eye examinations. Additionally, the research team will send annual newsletter updates to maintain regular contact with all participants. If a participant misses a scheduled clinic visit, the trial staff will try to contact the participant via telephone or post to reschedule the visit as soon as possible. Participants who reach the primary endpoint diagnosis during the trial and cannot attend scheduled intermediate visits are encouraged to stay within the trial and attend the final 48-month clinical eye exam to complete longitudinal data.

### Data management {26}

Data will be captured using a REDCap Database designed to record the data on the trial electronic Case Report Forms (eCRFs). REDCap is a secure web application that can be tracked, checked, and audited. All records and questionnaire data will be maintained and stored according to NHMRC guidelines. All contact details of participants are held in a secure, password-protected database or in locked filing cabinets in secure document storage facilities at QIMR Berghofer, to which access is restricted to personnel directly involved in the project. All documents and records related to the study will be kept for at least fifteen years following the trial completion. Destruction of these documents requires prior written agreement from the Sponsor.

### Confidentiality {33}

A study monitor appointed by QIMR Berghofer or regulatory or health authorities may review medical records of study participants for validation or audit purposes or to ensure adherence to this protocol and all applicable laws and regulations. QIMR Berghofer will not reveal the identity of any research participant to a third party, unless legally allowed or mandated. Access to information that identifies a study participant will be limited to the Principal Investigator and designated study staff. Each study participant will receive a unique identifier, and the Principal Investigator and study staff will not record any identifying information on the CRF. Only de-identified (coded with a unique patient ID) study questionnaires will be stored on secure password-protected computers at QIMR Berghofer (for online questionnaires) or in locked filing cabinets in secure document storage facilities at QIMR Berghofer (physical questionnaires). Data will be analysed without access to identifying information.

## Statistical methods

### Statistical methods for primary and secondary outcomes {27a}

Logistic regression will be used for the primary outcomes to compare the proportion of individuals diagnosed with glaucoma between the high-risk intervention and control arms, and the proportion commencing treatment between the high-risk and low-risk intervention arms. Effects of intervention (eye exam frequency) or risk group will be measured using the odds ratio (OR) with its 95% confidence interval (CI) and p-values. Statistical methods for the supplementary secondary objective to compare the proportion of individuals diagnosed with glaucoma between the high-risk control arm and the low-risk intervention arm will be analogous to those used for the primary objectives.

Linear regression will be employed for secondary outcomes to evaluate changes in quantitative outcomes, including VCDR, visual field, and retinal thickness. The intervention effect will be measured as the linear regression beta with its 95% CI and p-values.

Age and sex will be included as standard covariates for regression models.

### Who will be included in each analysis {27b}

High-risk intervention and control arms will be included in the analysis for Primary Objective 1. High-risk and low-risk intervention arms will be included in the analysis for Primary Objective 2. High-risk intervention and control arms will be included in the analysis for the secondary quantitative analyses. The high-risk control arm and the low-risk intervention arm will be included in the analysis for the supplementary secondary objective to test whether the risk prediction algorithm can successfully predict glaucoma development in the high-risk group.

### How missing data will be handled in the analysis {27c}

Missing data for the primary outcome will be handled using appropriate methods such as imputation or the last observation carried forward approach. We do not anticipate having missing data for age or sex, but if required, missing covariates will be handled by multiple imputation methods or other appropriate techniques (e.g., complete case analysis). Any deviations from the statistical analysis plan will be documented and explained in the clinical trial report.

### Methods for additional analyses (e.g., subgroup analyses) {27d}

Exploratory subgroup analyses will examine the group effect by baseline characteristics such as age group and sex. We will also conduct exploratory stratified subgroup analyses using only the top half of the high risk group (i.e. top 12.5% risk group) and the bottom half of the low risk group (i.e. bottom 12.5% risk group), for both primary aims. These analyses will be exploratory, and no formal multiplicity adjustment will be made.

The results should be interpreted with caution. If multiple secondary endpoints or subgroup analyses are performed, the Bonferroni correction may be applied to control the Type I error rate. If applicable, competing risks will be modeled using Fine and Gray regression models to account for the presence of other competing events that may prevent disease onset. Potential confounders will be identified based on clinical judgment and prior literature. These will be adjusted for in the logistic regression model. If confounders are not balanced between groups at baseline, they will be included as covariates in the statistical model.

### Interim analyses {28b}

At the two-year time point, we will collect data on both the control and intervention arms. If at the two-year time point there is a statistically significant difference between the control and intervention groups for Primary Objective 1 outcome, we will cease the trial. To ensure good power for the four-year time point, we will adopt the O’Brien-Fleming alpha method for interim monitoring. This method sets a stringent alpha level for the interim analysis so that the four-year analysis requires a very slightly adjusted alpha, while controlling the overall type 1 error rate. With this method, with a single two-year interim analysis, the alpha for the interim analysis will be set at 0.0027, and the alpha for the four-year time point will be set at 0.0246. These alpha levels are set based on the tabulation at https://online.stat.psu.edu/stat509/lesson/9/9.5, with the alpha divided by 2 as a one-sided test is applied.

### Protocol and statistical analysis plan {5}

The trial protocol is registered and accessible via the Australian New Zealand Clinical Trials Registry (ACTRN12625001201460). The Statistical Analysis Plan (SAP) is integrated into the study protocol, and any standalone or updated versions of the SAP will be made available as additional files prior to the locking of the trial database.

## Oversight and monitoring

### Composition of the coordinating centre and trial steering committee {3d}

The trial is centrally coordinated at the QIMR Berghofer Medical Research Institute. The Coordinating Principal Investigator oversees the overall implementation of the study and all the data analysis and interpretation. The Statistical Genetics Lab research team manages day-to-day operations, including participant recruitment, consenting, follow-up, and data collection. The Statistics Group is responsible for randomization and preliminary information about study progress reports.

### Composition of the data monitoring committee, its role and reporting structure {28a}

The trial has a Data and Safety Monitoring Board (DSMB), including a statistician and an independent ophthalmologist. The DSMB works independently to provide assessments of participant safety and trial progress, and will make decisions about the trial’s continuation. They will review data made available at the 24-month interim time point by the research team, including a cumulative list of serious adverse events (SAEs) after the treatment completion, information about the study’s progress, including enrollment rates, and any medical or ethical considerations that might affect the decision to continue the study.

### Frequency and plans for auditing trial conduct {29}

Trial conduct is monitored through frequent contacts by phone and in-person site visits with the responsible Investigator to enable the Study Monitor to facilitate the work and fulfil the objectives of the study. To enable the Study Monitor to maintain current, personal knowledge of the study, the monitoring procedures involve review of the study records and comparison with source documents, and observation and discussion of the study conduct with the Investigator. It is also the Study Monitor’s responsibility to monitor Protocol adherence, CRF completion, and the relationship between the Investigator and QIMR Berghofer. To ensure data accuracy, representatives from both the Study Monitor and regulatory authorities have required direct access to source documents. The sponsor, QIMR Berghofer, or its designated representative, is responsible for organising, monitoring, and ensuring the quality of the study. Additionally, self-monitoring will be conducted by the participating optometrists and service providers.

### Protocol amendments {31}

The Investigator must obtain written approval from QIMR Berghofer and the Human Research Ethics Committee (HREC) before making any protocol amendments. If a protocol amendment requires modifications to the informed consent form, the revised form prepared by the Investigator must receive approval from the reviewing HREC. The Principal Investigator is responsible for submitting the amendment to the HREC for approval, obtaining the written approval, and providing a copy to the Sponsor. The Sponsor will decide if notification to the local regulatory authority is required for the protocol modification. Completed and signed protocol amendments will be distributed to all individuals on the circulation list for the original protocol. Any training required by the amendment must be provided to study staff by the Principal Investigator. The original signed copy of the amendments will be stored in the study file alongside the original protocol. It is important to note that if a protocol amendment significantly changes the study design or potential risks to participants, consent from each participant must be obtained to continue participation.

### Dissemination policy {8}

The trial results will be communicated to the scientific community through peer-reviewed publications and reporting in the ANZCTR registry. Data will not be made publicly available until the manuscript is accepted for publication. Participants are kept informed via annual update newsletters during the trial. When the trial is completed, participants may opt to receive their predicted risk through an information sheet and will be offered a telemedicine appointment with a genetic counsellor to answer relevant questions if they select this option. After the publication of the main trial results, de-identified IPD will be made available to other researchers for any type of analysis via email requests to the trial custodian.

## Discussion

Current glaucoma diagnosis primarily relies on opportunistic findings, leaving nearly half of cases undiagnosed until irreversible visual damage occurs. The delayed diagnosis accelerates disease progression, with glaucoma claiming 11% of total blindness in people over 50 years old [13]. This underscores the need for a better screening framework to support early diagnosis and prevent blindness. With effective risk stratification ability validated in previous studies, PRS has emerged as a promising tool to enhance screening strategies, ensuring more intensive monitoring directed towards high-risk individuals while reducing unnecessary check-ups for those at lower risk, thereby optimising resource allocation.

To evaluate PRS utility in refining screening intervals, we will recruit participants from an existing cohort with a family history of glaucoma, which exhibits a higher event rate compared to the general population, where glaucoma prevalence is relatively low. This approach helps ensure the necessary sample size to meet sufficient statistical power to detect PRS utility within the limited follow-up time. Additionally, blinding risk profiles to both clinicians and participants is applied to minimise diagnosis bias and prevent participants from experiencing increased anxiety or seeking external care, which could affect the study results.

Based on previous findings regarding PRS utility in risk stratification, particularly when integrated with other risk factors, we have developed a simple multivariable model for glaucoma risk prediction. The core components of the prediction model, including PRS, *MYOC* status and genetic ancestry, can be obtained from a single saliva sample and remain constant throughout a person’s life. When combined with age, sex, and family history, the model provides an easily accessible risk estimate for real-world practice to guide personalised screening strategies. If our approach shows effectiveness in improving early diagnosis in the high-risk group, it will serve as evidence to support a future risk-tier screening strategy and determine an appropriate screening interval for at-risk individuals in the Australian healthcare system.

However, there are some limitations that need to be acknowledged. Firstly, the current participant pool is primarily of European ancestry, limiting the overall diversity, although our model includes ancestry-calibrated estimates, and participants from a wide range of ancestry groups were included. Additionally, the study period of four years, which is sufficient for the primary outcomes’ assessment, may be too short to fully explore the effects of risk-stratified screening strategies on long-term visual field outcomes and quality of life. Finally, quantitative secondary endpoints can be influenced by glaucoma treatment initiation during follow-up, making it difficult to interpret results. To address this, we will adjust the analyses for average treatment effects where possible using estimates from previous literature [6,14–16].

## Trial status

The first participant consented on 5th January 2026, with trial recruitment expected to complete by February 2027.

## Data Availability

No new data were generated or analysed for this study protocol. Data from the Genetics of Glaucoma study referred to in the Background are described in the cited publications. After publication of the main trial results, de-identified individual participant data will be made available to researchers on request to the trial custodian, Professor Stuart MacGregor.

## Abbreviations

AE: Adverse Event
AFR: African
AMR: American
CRF: Case Report Form
DSMB: Data Safety and Monitoring Board
EAS: East Asian
EUR: European
FH: Family History
GL: Glaucoma
GOG: Genetics of Glaucoma
GWAS: Genome-Wide Association Studies (GWAS)
HREC: Human Research Ethics Committee
IOP: Intraocular Pressure
PC: Principal Component
POAG: Primary Open-Angle Glaucoma
PRS: Polygenic Risk Score
QA: Quality Assurance
QoL: Quality of Life
REDCap: Research Electronic Data Capture
SAE: Serious Adverse Event
SAS: South Asian
UKB: UK Biobank
UPs: Unanticipated Problems
VCDR: Vertical Cup-to-Disc Ratio
VFI: Visual Field Index

## Declarations

## Acknowledgements

The trial was funded through Australian NHMRC Grant 2034568. Additionally, PG and AWH are supported by NHMRC Investigator grants, OMS by the Snow Medical Research Foundation (Grant No. PF2019-040), DAM by Glaucoma Australia, and Telethon. We thank David Whiteman and Catherine Olsen for coordinating all aspects of the QSKIN study.

## Authors’ contributions {3a}

SM, PG, and AWH designed the trial. SM and RY drafted the trial protocol, with contributions from NQL, PG, AP, WY, and AWH. SM, RY, and NQL were responsible for identifying study participants, with statistical analysis conducted by NQL, SM, and GN. AWH, DAM, and OMS assisted with clinical review of participants. NQL and SM wrote the manuscript. All authors provided critical input and assisted with the drafting of the manuscript.

## Sources of funding and other support {7a}

This clinical trial has been funded through NHMRC Grant 2034568 (MacGregor 2025-2029). The funder does not have authority or a role in the design, conduct, analysis, or reporting of the trial.

## Availability of data and materials {6}

All de-identified individual participant data (IPD) will be shared specifically with researchers after the publication of the main trial results. There are no specific requirements for requesting access, and the data could be used for any type of analysis with no restrictions on data re-use. Requests for data can be made by emailing the trial custodian at.

## Ethics approval and consent to participate {30}

This study has received ethical approval from the Queensland Institute of Medical Research Berghofer Human Research Ethics Committee. The trial is conducted in compliance with the World Medical Association Declaration of Helsinki and the NHMRC National Statement on Ethical Conduct in Human Research (2023). Written, informed consent to participate will be obtained from all participants.

## Consent for publication

Not applicable.

## Competing interests {7b}

SM, AWH, and OMS are co-founders of Seonix Bio. SM, AWH, and OMS hold stock in Seonix Bio. GN is an employee of Seonix Bio. The entity did not fund the trial.

## Authors’ information (optional)

Not applicable.

## Notes

### Clinical Trial

ACTRN12625001201460

### Clinical Protocols

https://www.anzctr.org.au/Trial/Registration/TrialReview.aspx?id=390153&isReview=true

### Author Declarations

Human Research Ethics Committee of the Queensland Institute of Medical Research Berghofer Medical Research Institute, Brisbane, Australia, gave ethical approval for this work (approval number P4006).

